# Contingency management delivered by peer support workers to promote attendance among people with psychosis and drug or alcohol problems: a cluster randomised feasibility trial (COMPEERS)

**DOI:** 10.64898/2026.12.16.26370546

**Authors:** Nicola Metrebian, Suzanne Jolley, Ewan Carr, Sarah Nilsen, Tim Weaver, James Shearer, Sarah Strong, James Duffy

## Abstract

**Background:** People with psychosis and co-occurring drug or alcohol problems (dual diagnosis; DDp) are less likely to attend and engage with community mental health care. Contingency management (CM) increases treatment attendance in substance use services but has not been evaluated in community mental health teams (CMHTs) and has rarely been delivered by peer support workers (PSWs).

**Aims:** To assess the feasibility of a confirmatory cluster randomised trial of CM to promote attendance at peer support (PS) for people with DDp.

**Method:** Six CMHTs in one South London NHS trust were randomised (1:1) to PS with text-message reminders and CM (PS+CM) or to PS with text-message reminders alone (PS-CM). CM comprised a £10 voucher for each on-time attended weekly PS session, plus a bonus for four consecutive sessions, over 12 weeks; PS then tapered over weeks 13–24. Feasibility was assessed against ten prespecified traffic-light progression criteria. Attendance and other outcomes were summarised descriptively. Trial registration: ISRCTN90137206.

**Results:** Thirteen of 18 PSWs who expressed an interest enrolled. Of 183 service users screened, 110 (60%) were eligible and 42 (38% of those eligible) consented, against a target of 80; 41 were analysed (27 PS+CM, 14 PS-CM). Four criteria were green (PSW uptake; eligibility; attendance recorded at 551 of 568 sessions (97%); CM adherence, 6 of 7 PSWs), five amber (PSW numbers; consent; enrolment; engagement questionnaire completion; 12-week clinical-record outcomes, 14/41 (34%)) and one red (complete baseline clinical assessments, 0/41; any baseline measure, 7/41 (17%)). Consent was higher in PS+CM clusters (47% v. 27%). On-time attendance at PS sessions during weeks 0–12 was 43% (125/293 sessions) in PS+CM and 14% (21/149) in PS-CM. No adverse events were judged probably or definitely related to the intervention.

**Conclusions:** A confirmatory trial appears feasible with changes: more effective recruitment of service users, recruitment procedures that limit differential selection between arms, and outcome data collected directly by researchers rather than extracted from routine clinical records.

## Introduction

Between 20% and 37% of people with psychosis attending UK community mental health teams (CMHTs) have current drug or alcohol problems, and around 40% have such problems at some point in their lives (1,2). People with this dual diagnosis (DDp) have higher rates of relapse, hospital admission, mortality and social problems than people with psychosis alone, and their care is more costly (2–8).

International guidelines recommend integrated care for DDp, combining medical and psychosocial interventions for both conditions. In England, recent NHS frameworks aim to increase the availability in CMHTs of psychosocial interventions, specialist dual diagnosis practitioners and peer support (9,10). However, DDp predicts poor attendance and engagement with treatment, so people with DDp are less likely to benefit from these services. The National Institute for Health and Care Excellence (NICE) has called for research on approaches that promote attendance among people with DDp (2,8).

Contingency management (CM) is a behavioural intervention, based on operant conditioning, in which a positive reinforcer (usually a modest financial incentive) is given each time a target behaviour, such as attendance, is verified. It is delivered alongside existing treatment. Meta-analyses show that CM reduces illicit drug use (11–13) and increases treatment attendance (14) among people with substance use disorders, and our group has shown that CM increases attendance in UK drug services (15,16). NICE recommends CM for drug misuse (17). Systematic reviews suggest that financial incentives improve adherence among people with severe mental illness (18) and that CM reduces substance use among people with psychosis (19), but there is little evidence on CM to promote attendance among people with DDp in community mental health services.

Peer support (PS) is provided by people with lived experience of mental health or substance use difficulties, who offer emotional and practical support (20–22). NICE recommends PS for people with psychosis and for people with substance use problems (23), and PS may offer opportunities for culturally matched care, which some service users prefer. Provision of PS across CMHTs is inconsistent, however, and PSWs rarely receive specialist training or supervision in working with DDp. Text-message appointment reminders improve attendance among people with psychosis and among people with substance use problems (24–26), and CMHTs use them routinely but inconsistently.

In COMPEERS, CM reinforces attendance at PS, and the PSW then supports engagement with the wider care plan. CM has rarely been delivered by PSWs (27), and it is not known whether CMHTs can identify and recruit people with DDp, whether PSWs can deliver CM as intended, or whether outcomes can be collected in this setting. We therefore conducted a cluster randomised feasibility trial (COMPEERS), the protocol for which has been published (28).

### Aims and objectives

The aim was to assess the feasibility of a confirmatory cluster randomised trial of the clinical and cost-effectiveness of CM to promote attendance at PS among people with DDp. The objectives were to:

1. recruit six CMHTs (clusters) and two to four PSWs per cluster;
2. estimate the numbers of service users who were eligible and who consented;
3. assess whether PSWs could deliver CM with adequate adherence to the protocol;
4. assess completion rates for the proposed primary outcome (attendance at PS sessions) and for secondary outcomes collected by PSWs (engagement ratings; EQ-5D-5L) and from clinical records (attendance at other care-plan appointments; DIALOG; AUDIT; ASSIST-Lite; service use);
5. estimate parameters to inform the sample size of a confirmatory trial, including the intraclass correlation coefficient (ICC) for the primary outcome;
6. estimate intervention and service-use costs; and
7. explore acceptability using qualitative interviews (reported separately). The full list of 14 objectives is given in the protocol (28).

## Methods

### Design and setting

COMPEERS was a two-arm, parallel-group, cluster randomised feasibility trial with CMHTs as clusters (Figure 1). Clustering at team level avoided contamination between arms within a team. The trial was set in South London and Maudsley NHS Foundation Trust (SLaM), which serves around 1,500 people with DDp across four London boroughs. We recruited six CMHTs, including two specialist homelessness teams, in Lambeth and Southwark, two inner London boroughs with high rates of psychosis and substance use. The trial is reported following the CONSORT 2010 extensions for cluster randomised trials and for randomised pilot and feasibility trials (29,30). It was approved by the London – Bloomsbury Research Ethics Committee (REC reference 24/LO/0264) on 5 June 2024 and registered (ISRCTN90137206) on 5 July 2024. The protocol has been published (28).

**Figure 1.**
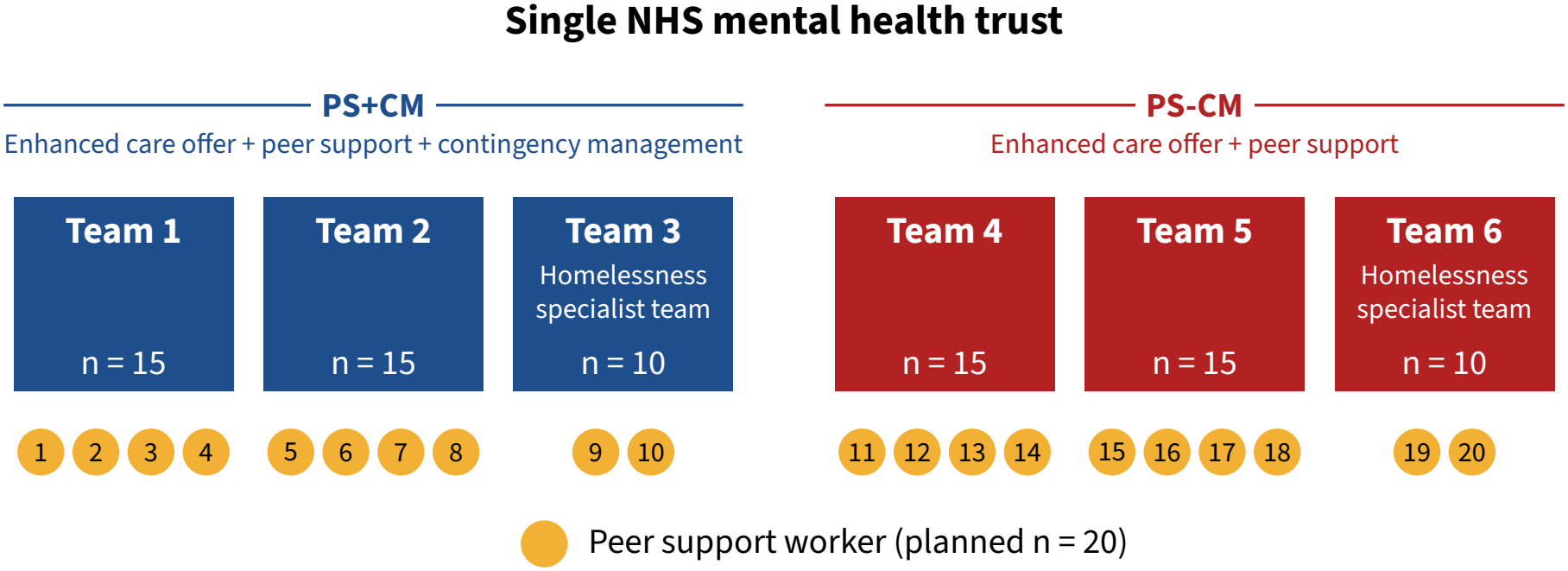
Trial clusters and peer support workers. Six community mental health teams (clusters) in one NHS trust were randomised 1:1. n is the planned number of service-user participants per team (planned total 80); circles show the planned peer support workers. PS+CM: peer support with contingency management; PS-CM: peer support without contingency management.

### Participants

PSWs were adults employed in peer support roles in SLaM with lived experience of mental health problems (preferably DDp) and experience of supporting others.

Service users were eligible if they were aged 18 or over; receiving care from a participating CMHT; had a schizophrenia spectrum psychotic disorder and drug or alcohol problems, according to the treating team’s working diagnoses as recorded in the clinical record; and were able, in the clinical judgement of the treating team, to give informed consent and to participate safely. There were no exclusion criteria.

### Recruitment

Service users were identified by two routes. First, an established algorithm applied to the SLaM Clinical Record Interactive Search (CRIS) system identified people with co-occurring psychosis and drug or alcohol problems on each team’s caseload who had agreed to be contacted about research through the trust’s Consent for Contact (C4C) register; the treating team then confirmed eligibility. Second, after this initial exercise, CMHT staff identified eligible service users, including those newly referred during the recruitment period, in consultation with senior team staff. Clinical staff approached service users whom they judged able to consent and participate safely, and asked for permission for a research worker to contact them. The research worker then explained the study and took written informed consent. Teams also provided aggregate counts of their caseload with psychosis, drug or alcohol problems and DDp, to describe the target population.

### Sample size

As one aim was to estimate parameters for a confirmatory trial, no formal sample size calculation was done. We aimed to recruit about 80 participants (10–15 per CMHT), enrolling about eight per month (one to two per cluster) and screening about 400 service users (50–75 per cluster). A sample of 80 would allow a 12-week completion rate of 80% to be estimated to within ±10% (95% confidence interval).

### Randomisation

The six CMHTs were randomised (1:1) to PS+CM or PS-CM by the trial statistician (EC) before recruitment began, using blocked randomisation to give three clusters per arm. The sequence was generated in R. Because the study was not designed to estimate effectiveness, participants, PSWs, clinical teams and researchers were not masked to allocation. After giving consent, participants were asked whether they knew which arm their team had been allocated to.

### Interventions

All participants continued to receive usual care, comprising at least monthly meetings with a care coordinator and access to the treatments set out in their Individualised Care Plan. In both arms, participants were also offered weekly PS sessions for 12 weeks (weeks 0–12), focusing on psychoeducation, coping strategies and self-management, followed by tapered PS over weeks 13–24. PSWs sent text-message reminders for each session using a standard template personalised with the PSW’s and participant’s names and the time and place of the session. Three reminders were sent: when the session was arranged, the day before and on the day. The messaging system recorded the time and content of each message.

In the PS+CM arm, PSWs also delivered CM during weeks 0–12. Participants received verbal praise and a £10 supermarket voucher for each PS session attended on time (within 15 minutes of the appointment time) and a £10 bonus for every four consecutive sessions attended (maximum £150). The incentive was withheld for late or missed sessions. CM was delivered in the first 5–10 minutes of each session. The PS-CM arm received PS and text-message reminders without CM. The 12-week treatment period was chosen on the basis of previous CM research, most of which used treatment periods of about 12 weeks (14), and consultation with service users and clinicians. PS was tapered rather than stopped because participants in our previous CM research found abrupt cessation of support difficult, and this was supported by our patient and public involvement group.

### Training, supervision and adherence

All PSWs were trained in PS for people with psychosis and drug or alcohol problems in a CMHT context, and attended weekly group supervision with an experienced psychologist. PSWs in the PS+CM arm also attended a one-day training session on the principles and practice of CM, including simulation and role-play, supported by a CM manual. Their supervisor was trained in CM and was joined at least monthly by CM experts. PSWs in the PS-CM arm were supervised by a psychologist without CM training. The CM component of each session was audio-recorded. Two members of the study team rated a sample of recordings using the CM Adherence Rating Scale (10 items, each rated on a 4-point scale), developed for previous CM research and adapted for UK services (16).

### Data collection

Demographic data were recorded at enrolment. PSWs recorded attendance, text messages sent, CM delivery and adverse events on a session record at each session, together with attendance at other care-plan appointments reported by the participant. At weeks 0, 12 and 24, PSWs completed the EQ-5D-5L (31) with participants and collected engagement ratings from the participant, the PSW and the care coordinator. DIALOG, AUDIT and ASSIST-Lite scores, attendance at usual-care appointments, service use and adverse events were extracted from the electronic clinical record by the research worker. As there was no research baseline assessment, baseline clinical measures were taken from the record (see Statistical analysis for the assessment windows). Table 1 summarises the schedule of procedures.

**Table 1.** Trial procedures.

|  | Week |  |  |  |  |  |  |  |
|  | −6 to 0 | −1 to 0 | Baseline (0) | 0–12 | 12 | 13–24 | 24 | Study end |
|---|---|---|---|---|---|---|---|---|
| **Engagement** |  |  |  |  |  |  |  |  |
| Team consent to participate | • |  |  |  |  |  |  |  |
| Screening | • |  |  |  |  |  |  |  |
| Participant contact by team | • |  |  |  |  |  |  |  |
| Consent for research contact | • |  |  |  |  |  |  |  |
| Participant contact: study information and consent |  | • |  |  |  |  |  |  |
| Enrolment |  | • |  |  |  |  |  |  |
| **Intervention** |  |  |  |  |  |  |  |  |
| PS + TM (all participants) |  |  |  | • |  | • |  |  |
| CM (CM arm only) |  |  |  | • |  |  |  |  |
| **Assessment** |  |  |  |  |  |  |  |  |
| PSW session attendance |  |  |  | • |  | • |  |  |
| PSW engagement in care plan |  |  |  | • |  | • |  |  |
| PSW adverse events |  |  |  | • |  | • |  |  |
| PSW EQ-5D |  |  | • |  | • |  | • |  |
| Patient-rated engagement with PSW and team |  |  | • |  | • |  | • |  |
| PSW-rated engagement with patient |  |  | • |  | • |  | • |  |
| Team-rated engagement with patient |  |  | • |  | • |  | • |  |
| RW extracts DIALOG, ASSIST-Lite and AUDIT from clinical records |  |  | • |  | • |  | • |  |
| RW extracts service use and adverse events from clinical records |  |  | • |  | • |  | • |  |
| **Adherence** |  |  |  |  |  |  |  |  |
| PSW PS + TM adherence |  |  |  | • |  |  |  |  |
| PSW CM adherence (CM arm only) |  |  |  | • |  |  |  |  |
| **Experience of participating** |  |  |  |  |  |  |  |  |
| Qualitative staff interview |  |  |  |  |  |  |  | • |
| Qualitative PSW interview |  |  |  |  |  |  |  | • |
| Qualitative participant interview |  |  |  |  |  |  |  | • |

Columns show weeks. CM: contingency management; PS: peer support; PSW: peer support worker; RW: research worker; TM: text message.

### Outcomes

Feasibility outcomes were:

1. the number of PSWs who expressed an interest and the percentage who enrolled;
2. the number and percentage of screened service users who were eligible, with reasons for ineligibility;
3. the number and percentage of eligible service users who consented, with reasons for declining;
4. the number of participants enrolled per week;
5. the percentage of offered PS sessions at which attendance was recorded;
6. the percentage of engagement questionnaires completed at 0, 12 and 24 weeks;
7. the percentage of participants with any 12-week clinical-record outcome;
8. the percentage of participants with complete baseline clinical assessments; and
9. adherence to the CM protocol.

The protocol specified the number of PSWs approached as the denominator for outcome 1. Invitations were circulated through mailing lists, so individual approaches were not counted, and we used expressions of interest instead.

Week 0 was the participant’s first PS session. Clinical-record measures were counted at baseline if recorded in the month up to and including week 0 (two months in a sensitivity analysis), and at 12 and 24 weeks if recorded within a month either side of the scheduled date. The protocol specified follow-up windows from the scheduled date to one month after; we widened them because routine records are not timed to the trial schedule. For outcome 7, a participant was counted if any measure was recorded in the 12-week window. For outcome 8 (‘complete baseline clinical assessments’ in the protocol), a participant was counted only if all ten clinical-record measures (AUDIT, seven ASSIST-Lite subscales and two DIALOG scales) were recorded in the baseline window; we also report the number with any baseline measure. An engagement questionnaire (outcome 6) was counted as complete if at least one item was recorded.

The proposed primary outcome for a confirmatory trial was on-time attendance at weekly PS sessions during weeks 0–12 (sessions attended on time as a percentage of sessions offered). Proposed secondary outcomes were on-time attendance at PS sessions during weeks 13–24; attendance at usual-care appointments during weeks 0–12 and 13–24; engagement, rated by the participant, PSW and care coordinator; DIALOG (32), AUDIT (33) and ASSIST-Lite (34) scores; inpatient and crisis-team episodes; health-related quality of life (EQ-5D-5L); and costs.

### Progression criteria

Ten progression criteria were prespecified, each with green (proceed), amber (proceed with changes) and red (do not proceed without major changes) thresholds (Table 2).

**Table 2.**
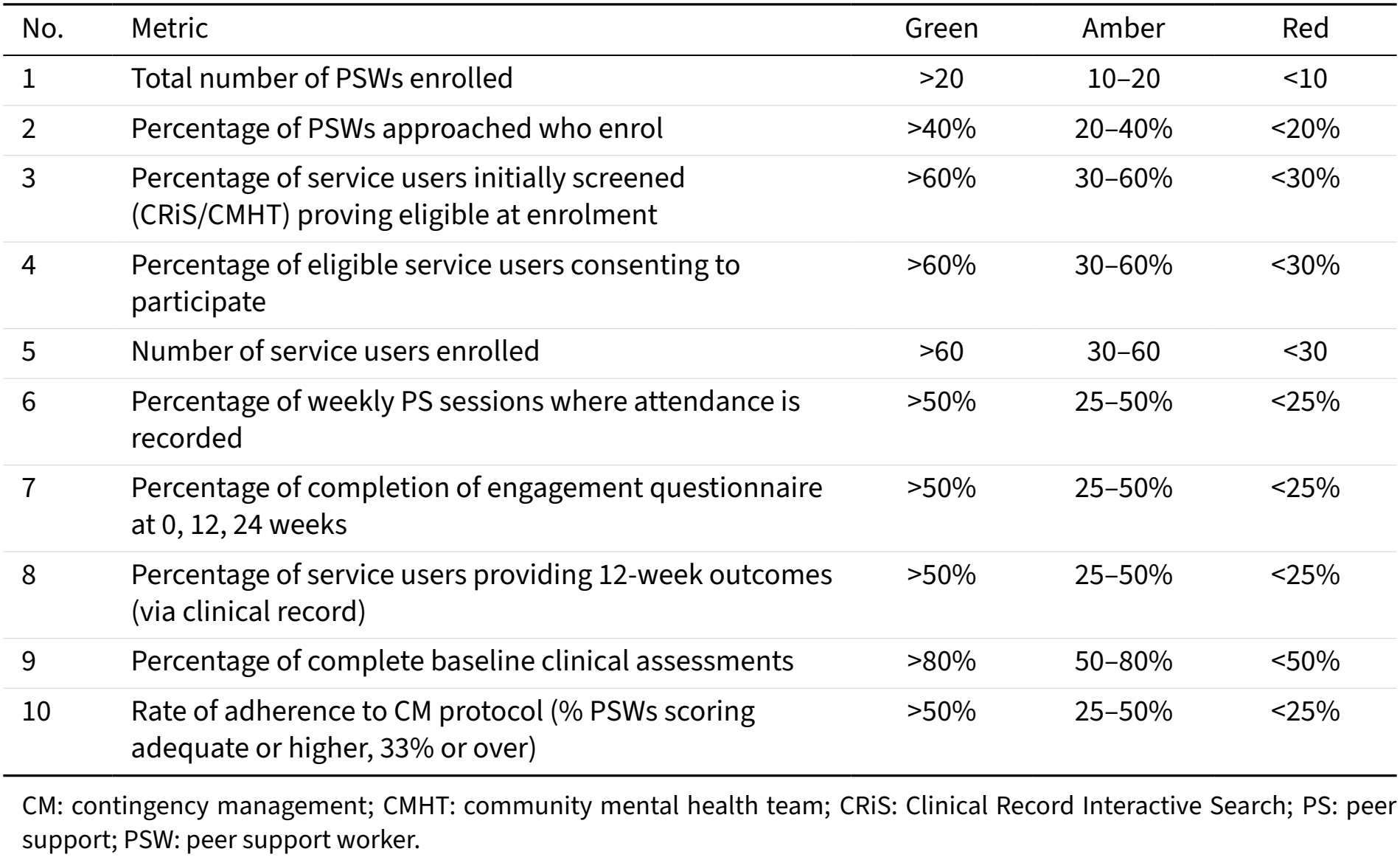
Progression criteria.

| No. | Metric | Green | Amber | Red |
|---|---|---|---|---|
| 1 | Total number of PSWs enrolled | >20 | 10–20 | <10 |
| 2 | Percentage of PSWs approached who enrol | >40% | 20–40% | <20% |
| 3 | Percentage of service users initially screened (CRiS/CMHT) proving eligible at enrolment | >60% | 30–60% | <30% |
| 4 | Percentage of eligible service users consenting to participate | >60% | 30–60% | <30% |
| 5 | Number of service users enrolled | >60 | 30–60 | <30 |
| 6 | Percentage of weekly PS sessions where attendance is recorded | >50% | 25–50% | <25% |
| 7 | Percentage of completion of engagement questionnaire at 0, 12, 24 weeks | >50% | 25–50% | <25% |
| 8 | Percentage of service users providing 12-week outcomes (via clinical record) | >50% | 25–50% | <25% |
| 9 | Percentage of complete baseline clinical assessments | >80% | 50–80% | <50% |
| 10 | Rate of adherence to CM protocol (% PSWs scoring adequate or higher, 33% or over) | >50% | 25–50% | <25% |

CM: contingency management; CMHT: community mental health team; CRiS: Clinical Record Interactive Search; PS: peer support; PSW: peer support worker.

### Health economics

Service use over 24 weeks from each participant’s first PS session was extracted from the clinical record. This covered contacts with the CMHT and other trust services, inpatient and crisis care, social care, police contact and prison. Contacts were costed using national unit costs (2023/24 prices) (35–37). Staff contact costs were based on the hourly cost of the relevant NHS Agenda for Change band, applied to the recorded direct, indirect and travel time; PSWs were costed at Band 3/4. Vouchers earned were taken from study records and checked against PSW session records. The cost of the intervention per participant comprised the PS sessions attended, costed from PSW salaries with overheads and non-face-to-face time, and the CM incentives earned. The costs of PSW training and supervision were shared across participants in both arms, except the CM training day, which was allocated to the PS+CM arm only. We planned to estimate quality-adjusted life years (QALYs) by the area under the curve, from EQ-5D-5L scores mapped to EQ-5D-3L utility values with the NICE-recommended crosswalk.

### Qualitative evaluation

Semi-structured interviews were held with clinicians involved in recruitment and with PSWs in both arms, and focus groups with participants in each arm. They explored factors affecting recruitment and the acceptability of PSW-delivered CM, and were analysed thematically. The findings will be reported separately.

### Statistical analysis

All analyses were descriptive; we did not test hypotheses or estimate treatment effects. The analysis population comprised all enrolled participants except one who withdrew and asked for their data to be removed. Participants who withdrew from the intervention only were included. Feasibility outcomes were reported as counts and percentages with 95% confidence intervals (Wilson method, not allowing for clustering) and compared with the progression criteria. For criteria measured at several timepoints, we used the lowest rating.

On-time attendance at PS sessions was summarised by arm and period as sessions attended on time out of sessions offered, and as the median (interquartile range, IQR) of participants’ percentages. Attendance at usual-care appointments was summarised as the median of participants’ percentages of scheduled appointments attended, excluding appointments with missing attendance. To inform the sample size for a confirmatory trial, we estimated the ICC for on-time attendance during weeks 0–12, on the latent scale, from a logistic regression of sessions attended out of sessions offered, with a random intercept for CMHT and a fixed effect for arm (lme4 (38)); a sensitivity model added a random intercept for participant. Analyses used R version 4.6.0.

### Health economic analysis

As planned in the protocol, we did a cost–consequence analysis. Mean (s.d.) costs were presented by arm alongside on-time attendance at PS sessions and, where estimable, QALYs, without combining costs and outcomes. Differences between arms were treated as preliminary.

## Results

### Recruitment and participant flow

All six CMHTs were recruited and began recruiting between 1 August and 21 November 2024; recruitment closed on 31 July 2025. Thirteen of 18 PSWs who expressed an interest enrolled (72%) between June 2024 and June 2025.

Between September 2024 and July 2025, 183 service users were screened (114 identified through CRIS and C4C, 69 by teams), of whom 110 (60%) were eligible (Figure 2; Table 3). The most common reasons for ineligibility were not having a dual diagnosis (25 of 73 ineligible), not receiving care from the team (21) and not being able to give informed consent (19). Of the 110 eligible, 42 (38%) consented and were enrolled: 14 of 51 (27%) in PS-CM clusters and 28 of 59 (47%) in PS+CM clusters. The most common reasons for declining were lack of interest (19), no reason given (11) and the length of the intervention (9). The median enrolment rate was one participant per week (IQR 0–2), against a planned rate of about two, and enrolment ranged from 2 to 17 participants per cluster. No participant reported knowing their team’s allocation at consent.

**Figure 2.**
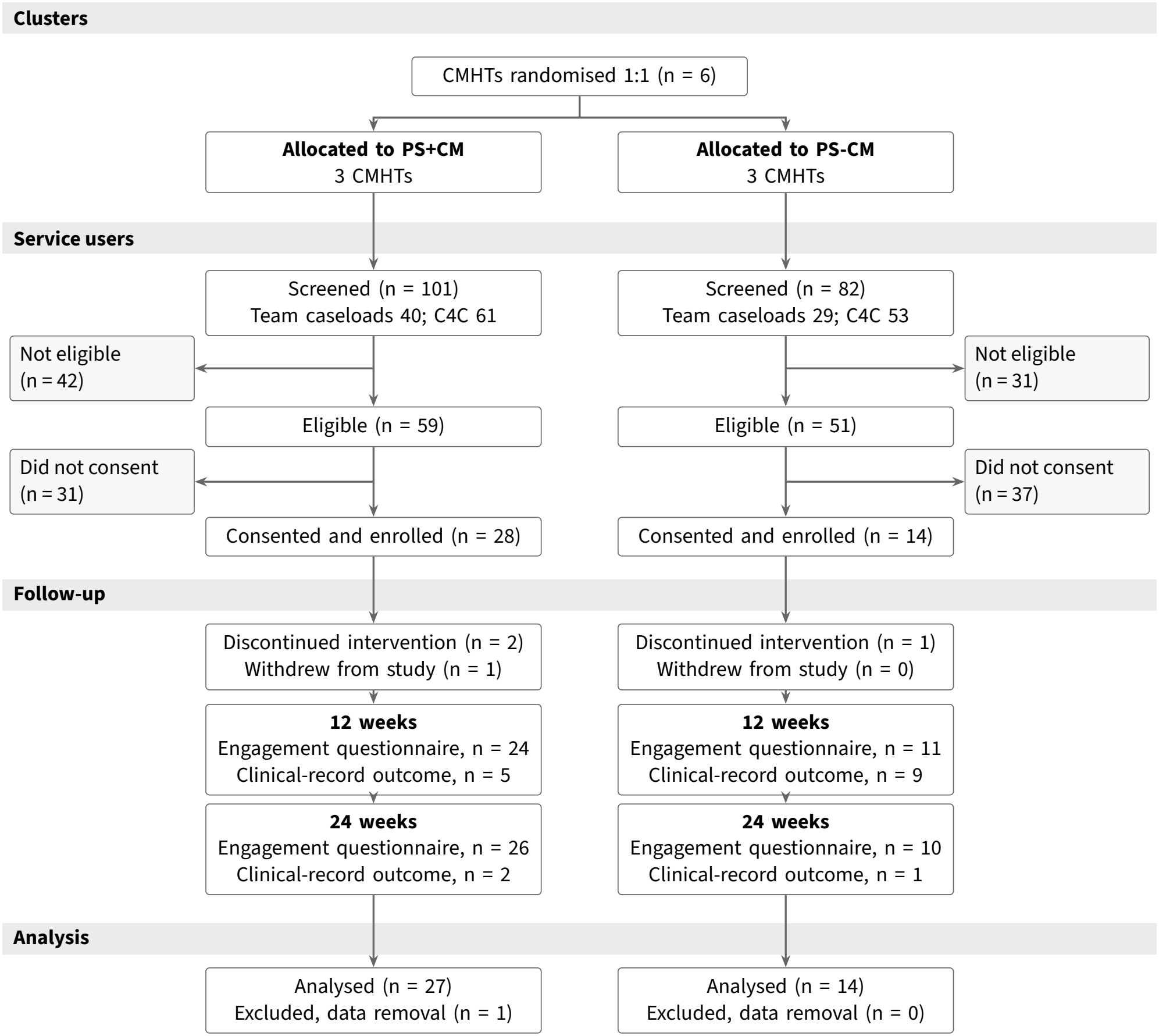
Flow of clusters and participants through the trial. C4C: Consent for Contact; CMHT: community mental health team. Engagement questionnaire: at least one of the four engagement ratings recorded. Clinical-record outcome: any clinical-record measure within one month either side of the scheduled date. Participants who discontinued the intervention remained in the study and the analysis. Excluded, data removal: withdrew from the study and asked for their data to be removed. PS+CM: peer support with contingency management; PS-CM: peer support without contingency management.

**Table 3.** Screening, consent and enrolment by arm.

|  | PS+CM | PS-CM | Total |
|---|---|---|---|
| **A. Screening, consent and enrolment** |  |  |  |
| Screened via C4C | 61 | 53 | 114 |
| Screened via teams | 40 | 29 | 69 |
| Total screened | 101 | 82 | 183 |
| No. eligible (% of those screened) | 59 (58%) | 51 (62%) | 110 (60%) |
| No. consented (% of those eligible) | 28 (47%) | 14 (27%) | 42 (38%) |
| No. enrolled (% of those consented) | 28 (100%) | 14 (100%) | 42 (100%) |
| **B. Reasons for ineligibility** |  |  |  |
| Not dual diagnosis | 15 (35.7) | 10 (32.3) | 25 (34.2) |
| Not receiving care | 12 (28.6) | 9 (29.0) | 21 (28.8) |
| Not able to provide informed consent | 12 (28.6) | 7 (22.6) | 19 (26.0) |
| Not receiving care AND not able to provide informed consent | 2 (4.8) | 3 (9.7) | 5 (6.8) |
| Not receiving care AND not dual diagnosis | 1 (2.4) | 2 (6.5) | 3 (4.1) |
| *Total screened* | 101 | 82 | 183 |
| *Total ineligible* | 42 | 31 | 73 |
| *Total eligible* | 59 | 51 | 110 |
| **C. Reasons for non-consent** |  |  |  |
| Not interested | 8 (13.6) | 11 (21.6) | 19 (17.3) |
| Declined to give a reason | 4 (6.8) | 7 (13.7) | 11 (10.0) |
| Intervention too long | 6 (10.2) | 3 (5.9) | 9 (8.2) |
| Other | 3 (5.1) | 3 (5.9) | 6 (5.5) |
| Does not consider self to have dual diagnosis | 3 (5.1) | 2 (3.9) | 5 (4.5) |
| Not able to contact | 3 (5.1) | 2 (3.9) | 5 (4.5) |
| Previous negative experience with research/mental health teams | 2 (3.4) | 3 (5.9) | 5 (4.5) |
| Already receiving adequate support | 1 (1.7) | 2 (3.9) | 3 (2.7) |
| Not appropriate to contact | 1 (1.7) | 2 (3.9) | 3 (2.7) |
| Discharged from team | 0 (0.0) | 2 (3.9) | 2 (1.8) |
| *Total eligible* | 59 | 51 | 110 |
| *Total declined consent* | 31 | 37 | 68 |

Values are n (%). In panel B, percentages are of those not eligible; in panel C, of those eligible. C4C: Consent for Contact. PS+CM: peer support with contingency management; PS-CM: peer support without contingency management.

One participant (PS+CM) withdrew from the study and asked for their data to be removed, leaving 41 in the analysis population (27 PS+CM, 14 PS-CM). Three participants withdrew from the intervention only (one PS-CM, two PS+CM) and remained in follow-up.

Participants had a mean age of 42.4 years (s.d. 11.6); 29 (71%) were male and 24 (59%) were Black (Table 4). The arms differed in ethnic composition: 12 of 14 (86%) PS-CM participants were Black, compared with 12 of 27 (44%) in PS+CM.

**Table 4.** Baseline characteristics of enrolled service users.

|  |  | PS+CM<br>(n = 27) | PS-CM<br>(n = 14) | Total<br>(n = 41) |
|---|---|---|---|---|
| Age | Mean (SD) | 43.8 (11.7) | 39.6 (11.4) | 42.4 (11.6) |
|  | Missing, n (%) | 0 (0.0%) | 0 (0.0%) | 0 (0.0%) |
| Sex | Female | 8 (29.6%) | 4 (28.6%) | 12 (29.3%) |
|  | Male | 19 (70.4%) | 10 (71.4%) | 29 (70.7%) |
|  | Other | 0 (0.0%) | 0 (0.0%) | 0 (0.0%) |
|  | Missing | 0 (0.0%) | 0 (0.0%) | 0 (0.0%) |
| Ethnicity | White | 8 (29.6%) | 2 (14.3%) | 10 (24.4%) |
|  | Black | 12 (44.4%) | 12 (85.7%) | 24 (58.5%) |
|  | Asian | 2 (7.4%) | 0 (0.0%) | 2 (4.9%) |
|  | Mixed | 1 (3.7%) | 0 (0.0%) | 1 (2.4%) |
|  | Other | 4 (14.8%) | 0 (0.0%) | 4 (9.8%) |
|  | Missing | 0 (0.0%) | 0 (0.0%) | 0 (0.0%) |
| AUDIT total score | Mean (SD) | — | — | — |
|  | Missing, n (%) | 27 (100.0%) | 14 (100.0%) | 41 (100.0%) |
| ASSIST-LITE total score | Mean (SD) | 8.5 (7.8) | — | 8.5 (7.8) |
|  | Missing, n (%) | 25 (92.6%) | 14 (100.0%) | 39 (95.1%) |
| DIALOG mean score | Mean (SD) | 5.2 (0.9) | 4.2 (0.5) | 4.6 (0.8) |
|  | Missing, n (%) | 25 (92.6%) | 11 (78.6%) | 36 (87.8%) |

Clinical measures are from routine clinical records: the record closest to the first peer support session, within the month before it (up to and including the first session). —: no data. PS+CM: peer support with contingency management; PS-CM: peer support without contingency management.

### Progression criteria

Four criteria met the green threshold, five were amber and one was red (Table 5).

**Table 5.** Progression criteria thresholds and observed values.

| No. | Criterion | Green | Amber | Red | Observed | 95% CI (%) | Rating |
|---|---|---|---|---|---|---|---|
| 1 | Total number of PSWs enrolled | >20 | 10–20 | <10 | 13 | – | **Amber** |
| 2 | Percentage of PSWs who expressed an interest who were then enrolled | >40% | 20–40% | <20% | 13/18 (72.2%) | 49.1 to 87.5 | **Green** |
| 3 | Percentage of service users initially screened proving eligible at enrolment | >60% | 30–60% | <30% | 110/183 (60.1%) | 52.9 to 66.9 | **Green** |
| 4 | Percentage of eligible service users consenting to participate | >60% | 30–60% | <30% | 42/110 (38.2%) | 29.6 to 47.5 | **Amber** |
| 5 | Number of service users enrolled | >60 | 30–60 | <30 | 42 | – | **Amber** |
| 6 | Percentage of weekly PS sessions where attendance is recorded | >50% | 25–50% | <25% | 551/568 (97.0%) | 95.3 to 98.1 | **Green** |
| 7 | Percentage of completion of engagement questionnaire at 0, 12, 24 weeks | >50% | 25–50% | <25% | 0w 70.7%; 12w 43.9%; 24w 40.2% | 0w 63.4 to 77.2; 12w 36.5 to 51.6; 24w 33.0 to 47.9 | **Amber** |
| 8 | Percentage of service users providing 12-week outcomes (via clinical record/RW; any measure; ±1 month of scheduled 12-week date) | >50% | 25–50% | <25% | 14/41 (34.1%) | 21.6 to 49.5 | **Amber** |
| 9 | Percentage of complete baseline clinical assessments (all measures; 1 month before week 0) | >80% | 50–80% | <50% | Complete: 0/41 (0.0%); any measure: 7/41 (17.1%) | Complete: 0.0 to 8.6; any measure: 8.5 to 31.3 | **Red** |
| 9 (S) | Sensitivity analysis: complete baseline clinical assessments (all measures; 2 months before week 0) | >80% | 50–80% | <50% | Complete: 0/41 (0.0%); any measure: 10/41 (24.4%) | Complete: 0.0 to 8.6; any measure: 13.8 to 39.3 | **Red** |
| 10 | Rate of adherence to CM protocol (% PSWs scoring adequate or higher, 33% or over) | >50% | 25–50% | <25% | 6/7 (85.7%) | 48.7 to 97.4 | **Green** |

Criterion 8: any clinical-record measure within ±1 month of the scheduled 12-week date (a deviation from the protocol window). Criterion 9 is rated on complete assessments (all 10 clinical-record measures in the month before the first peer support session); the number with any measure is shown alongside. 9 (S): sensitivity analysis using the two months before the first peer support session. 95% CI: Wilson score interval for each proportion, not allowing for clustering of sessions within participants or of participants within teams; criteria 1 and 5 are counts.

### Data completeness

Attendance was recorded at 551 of 568 offered PS sessions (97%). Engagement questionnaire completion fell from 71% at week 0 to 44% at week 12 and 40% at week 24 (Table 6). Ratings by care coordinators were the most complete (88%, 83% and 78% at weeks 0, 12 and 24) and ratings by participants the least complete (63%, 27% and 17% for ratings of the PSW).

**Table 6.** Number of engagement questionnaires completed at 0, 12 and 24 weeks.

|  | 0 weeks |  |  | 12 weeks |  |  | 24 weeks |  |  |
|  | PS+CM | PS-CM | Total | PS+CM | PS-CM | Total | PS+CM | PS-CM | Total |
|---|---|---|---|---|---|---|---|---|---|
| Participant rating of team worker | 18/27 (66.7) | 7/14 (50.0) | 25/41 (61.0) | 10/27 (37.0) | 1/14 (7.1) | 11/41 (26.8) | 7/27 (25.9) | 2/14 (14.3) | 9/41 (22.0) |
| Participant rating of PSW | 20/27 (74.1) | 6/14 (42.9) | 26/41 (63.4) | 10/27 (37.0) | 1/14 (7.1) | 11/41 (26.8) | 7/27 (25.9) | 0/14 (0.0) | 7/41 (17.1) |
| PSW rating of participant | 21/27 (77.8) | 8/14 (57.1) | 29/41 (70.7) | 16/27 (59.3) | 0/14 (0.0) | 16/41 (39.0) | 16/27 (59.3) | 2/14 (14.3) | 18/41 (43.9) |
| Team worker rating of participant | 26/27 (96.3) | 10/14 (71.4) | 36/41 (87.8) | 23/27 (85.2) | 11/14 (78.6) | 34/41 (82.9) | 22/27 (81.5) | 10/14 (71.4) | 32/41 (78.0) |

Cells show n/N (%), where N is the number of participants in the analysis population. A questionnaire was counted as completed if at least one item was answered. PS+CM: peer support with contingency management; PS-CM: peer support without contingency management.

Clinical measures were rarely available in the record. No participant had a complete baseline assessment, and 7 of 41 (17%) had at least one measure recorded in the month before week 0 (10 of 41 (24%) in the two months before). At 12 weeks, 14 of 41 (34%) had at least one measure within a month of the scheduled date, and at 24 weeks no more than 2 participants had any single measure. DIALOG was recorded for 5 participants at baseline and 8 at 12 weeks, AUDIT for none at baseline and 8 at 12 weeks, and ASSIST-Lite for no more than 2 at any timepoint (Tables 7a–7c). Inpatient episodes, crisis-team episodes and episode length were not extracted.

**Table 7a.** Availability of clinical outcomes at 0 weeks.

|  | 1 month before week 0 |  |  | 2 months before week 0 (sensitivity) |  |  |
|  | PS+CM<br>(n = 27) | PS-CM<br>(n = 14) | Total<br>(n = 41) | PS+CM<br>(n = 27) | PS-CM<br>(n = 14) | Total<br>(n = 41) |
|---|---|---|---|---|---|---|
| AUDIT | 0 (0%) | 0 (0%) | 0 (0%) | 1 (4%) | 0 (0%) | 1 (2%) |
| ASSIST (alcohol) | 2 (7%) | 0 (0%) | 2 (5%) | 2 (7%) | 0 (0%) | 2 (5%) |
| ASSIST (cannabis) | 2 (7%) | 0 (0%) | 2 (5%) | 2 (7%) | 0 (0%) | 2 (5%) |
| ASSIST (stimulants) | 2 (7%) | 0 (0%) | 2 (5%) | 2 (7%) | 0 (0%) | 2 (5%) |
| ASSIST (sedatives) | 2 (7%) | 0 (0%) | 2 (5%) | 2 (7%) | 0 (0%) | 2 (5%) |
| ASSIST (opioids) | 2 (7%) | 0 (0%) | 2 (5%) | 2 (7%) | 0 (0%) | 2 (5%) |
| ASSIST (other) | 2 (7%) | 0 (0%) | 2 (5%) | 2 (7%) | 0 (0%) | 2 (5%) |
| ASSIST (gambling) | 1 (4%) | 0 (0%) | 1 (2%) | 1 (4%) | 0 (0%) | 1 (2%) |
| DIALOG (life satisfaction) | 2 (7%) | 3 (21%) | 5 (12%) | 4 (15%) | 4 (29%) | 8 (20%) |
| DIALOG (treatment satisfaction) | 2 (7%) | 3 (21%) | 5 (12%) | 4 (15%) | 4 (29%) | 8 (20%) |

Number (%) of participants with at least one record of each measure in their clinical record within the window. Week 0 is the participant's first peer support session; scheduled follow-up dates are week 0 plus 12 or 24 weeks. The protocol does not specify a baseline window; the two-month window is a sensitivity analysis and includes the one-month window. PS+CM: peer support with contingency management; PS-CM: peer support without contingency management.

**Table 7b.**
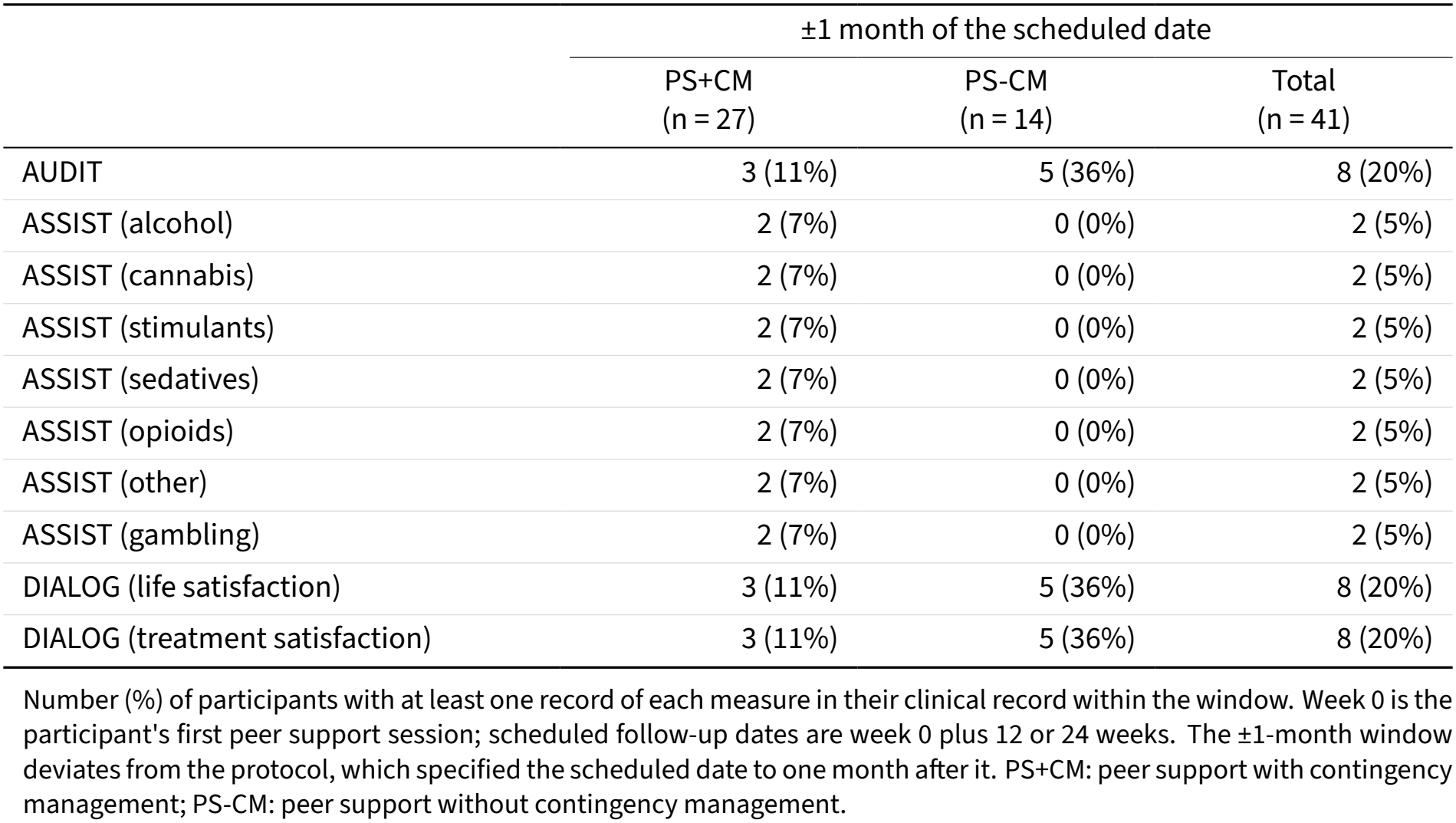
Availability of clinical outcomes at 12 weeks.

**Table 7c.** Availability of clinical outcomes at 24 weeks.

|  | ±1 month of the scheduled date |  |  |
|  | PS+CM<br>(n = 27) | PS-CM<br>(n = 14) | Total<br>(n = 41) |
|---|---|---|---|
| AUDIT | 1 (4%) | 0 (0%) | 1 (2%) |
| ASSIST (alcohol) | 0 (0%) | 0 (0%) | 0 (0%) |
| ASSIST (cannabis) | 0 (0%) | 0 (0%) | 0 (0%) |
| ASSIST (stimulants) | 0 (0%) | 0 (0%) | 0 (0%) |
| ASSIST (sedatives) | 0 (0%) | 0 (0%) | 0 (0%) |
| ASSIST (opioids) | 0 (0%) | 0 (0%) | 0 (0%) |
| ASSIST (other) | 0 (0%) | 0 (0%) | 0 (0%) |
| ASSIST (gambling) | 0 (0%) | 0 (0%) | 0 (0%) |
| DIALOG (life satisfaction) | 1 (4%) | 1 (7%) | 2 (5%) |
| DIALOG (treatment satisfaction) | 1 (4%) | 1 (7%) | 2 (5%) |

Number (%) of participants with at least one record of each measure in their clinical record within the window. Week 0 is the participant's first peer support session; scheduled follow-up dates are week 0 plus 12 or 24 weeks. The ±1-month window deviates from the protocol, which specified the scheduled date to one month after it. PS+CM: peer support with contingency management; PS-CM: peer support without contingency management.

### Adherence to CM

Thirty-one recordings from seven PSWs were rated. Of these, 25 (81%) were rated adequate or better and 12 (39%) good or better. Six of seven PSWs (86%) met the protocol criterion.

### Attendance

During weeks 0–12, 146 of 442 offered PS sessions (33%) were attended on time: 125 of 293 (43%) in PS+CM and 21 of 149 (14%) in PS-CM (Table 8a). The median participant attended 33% of offered sessions on time in PS+CM (IQR 17–71%) and 4% in PS-CM (IQR 0–23%). During tapering (weeks 13–24), 23 of 126 offered sessions (18%) were attended on time: 20 of 78 (26%) in PS+CM and 3 of 48 (6%) in PS-CM.

**Table 8a.** Attendance at peer support worker sessions.

|  | 0–12 weeks |  |  | 13–24 weeks |  |  |
|  | PS+CM<br>(n = 27) | PS-CM<br>(n = 14) | Total<br>(n = 41) | PS+CM<br>(n = 27) | PS-CM<br>(n = 14) | Total<br>(n = 41) |
|---|---|---|---|---|---|---|
| **Totals** |  |  |  |  |  |  |
| Appointments offered | 293 | 149 | 442 | 78 | 48 | 126 |
| Appointments attended | 125 | 21 | 146 | 20 | 3 | 23 |
| Appointments attended late | 3 | 7 | 10 | 1 | 2 | 3 |
| Percentage of appointments attended on time | 42.7 | 14.1 | 33.0 | 25.6 | 6.2 | 18.3 |
| **Per-participant summaries** |  |  |  |  |  |  |
| Median offered (IQR) | 12 (11, 12) | 12 (11.25, 12) | 12 (11, 12) | 4 (1, 4) | 4 (4, 4) | 4 (3, 4) |
| Median attended (IQR) | 3 (2, 8) | 0.5 (0, 2.5) | 2 (0, 6) | 0 (0, 1) | 0 (0, 0) | 0 (0, 1) |
| Median attended late (IQR) | 0 (0, 0) | 0 (0, 0.75) | 0 (0, 0) | 0 (0, 0) | 0 (0, 0) | 0 (0, 0) |
| Median percentage attended on time (IQR) | 33.3 (16.7, 70.8) | 4.2 (0, 22.5) | 18.2 (0, 58.3) | 0 (0, 25) | 0 (0, 0) | 0 (0, 25) |

IQR: interquartile range (25th, 75th percentile). PS+CM: peer support with contingency management; PS-CM: peer support without contingency management.

**Table 8b.** Attendance at treatment as usual (TAU) appointments.

|  | 0–12 weeks |  |  | 13–24 weeks |  |  |
|  | PS+CM<br>(n = 27) | PS-CM<br>(n = 14) | Total<br>(n = 41) | PS+CM<br>(n = 27) | PS-CM<br>(n = 14) | Total<br>(n = 41) |
|---|---|---|---|---|---|---|
| Median number scheduled | 8 | 7 | 8 | 9 | 9 | 9 |
| Median number attended (% of scheduled and non-missing) | 6 (76%) | 3 (44%) | 5 (60%) | 6 (67%) | 5 (67%) | 5 (67%) |
| Median number where attendance was missing (% of scheduled) | 0 (0%) | 0 (0%) | 0 (0%) | 1 (8%) | 1 (6%) | 1 (7%) |

Values are medians across participants. PS+CM: peer support with contingency management; PS-CM: peer support without contingency management.

After adjustment for arm, the between-cluster variance in on-time attendance during weeks 0–12 was estimated at zero (a boundary estimate, with or without a participant random intercept), giving an ICC of 0.

Participants attended a median of 60% of scheduled usual-care appointments during weeks 0–12 (76% in PS+CM, 44% in PS-CM) and 67% during weeks 13–24 (67% in both arms; Table 8b). Attendance was missing for a median of 0% of scheduled appointments in weeks 0–12 and 7% in weeks 13–24.

### Costs and quality of life

Of 2,417 service contacts recorded over 24 weeks, 268 (11%) had no contact time recorded and could not be costed. The mean cost of PS over 24 weeks was £409 (s.d. 160) per participant in PS+CM and £382 (s.d. 208) in PS-CM, and PS+CM participants earned a mean of £54 (s.d. 47; range 0–150) in vouchers. Mean total health, social care and criminal justice costs over 24 weeks were £2,753 (s.d. 1,834) in PS+CM and £2,341 (s.d. 2,613) in PS-CM (Supplementary Tables S1 and S2). EQ-5D-5L questionnaires were completed by 30 of 41 participants (73%) at week 0, 13 (32%) at week 12 and 9 (22%) at week 24, with lower completion in PS-CM at each timepoint (8/14, 1/14 and 2/14; Supplementary Table S3). QALYs were therefore not estimated.

### Safety

There were 155 adverse events among 33 participants (117 among 22 PS+CM participants; 38 among 11 PS-CM participants), including 34 serious adverse events among 14 participants (Supplementary Table S4). Serious adverse events comprised 19 hospital admissions or prolonged admissions, 11 periods in custody, 3 medically significant events and 1 death (PS-CM). None was judged probably or definitely related to the intervention or the study.

## Discussion

### Main findings

In this cluster randomised feasibility trial, CMHTs and PSWs could be recruited, PSWs delivered CM with adequate adherence, and attendance at PS sessions was recorded for almost every session offered. Four progression criteria were green, five amber and one red. Recruitment of service users reached about half of the target, and clinical outcomes extracted from routine records were largely missing. On-time attendance at PS sessions during the 12-week treatment period was 43% in the PS+CM arm and 14% in the PS-CM arm. This is a large difference (29 percentage points; on-time attendance was about three times higher in PS+CM) and suggests that PSW-delivered CM may increase attendance. However, the trial was not powered to estimate differences between arms, and the difference is based on three clusters per arm that differed in recruitment, so it needs to be tested in a confirmatory trial.

### Delivery of CM by PSWs

To our knowledge, this is the first trial of PSW-delivered CM in community mental health services. Six of seven PSWs met the adherence criterion, with training, a manual and supervision from a CM-trained clinician. This is consistent with a recent US programme in which PSWs delivered CM for harm-reduction goals (27). PSW recruitment was amber: 13 PSWs enrolled against a green threshold of more than 20. A confirmatory trial with more clusters would need PSWs to be identified for each team before randomisation.

### Recruitment of service users

Sixty per cent of screened service users were eligible, but only 38% of those eligible consented and the enrolment rate was half that planned. Recruitment varied widely between clusters (2 to 17 participants). One team had a specialist dual diagnosis practitioner who actively supported recruitment, and the two teams that recruited most participants also had the largest caseloads. The length of the intervention was the third most common reason for declining, so a shorter or more flexible offer might reduce refusals.

Consent was higher in PS+CM clusters (47%) than in PS-CM clusters (27%), and the arms differed in ethnic composition. Clusters were randomised before recruitment and neither clinical staff nor researchers were masked to allocation. Although no participant reported knowing their team’s allocation, staff who knew that their team was offering incentives may have approached service users differently. This pattern is a recognised source of bias in cluster randomised trials that recruit after randomisation (39,40). A confirmatory trial should identify participants before randomisation where possible or use recruiters who are unaware of allocation, and should monitor recruitment and baseline characteristics by arm.

### Collection of outcome data

Attendance at PS sessions, the proposed primary outcome, was recorded for 97% of offered sessions, and attendance at usual-care appointments was rarely missing. Clinical outcomes extracted from routine records were largely missing: no participant had a complete baseline assessment (the red criterion), only 17% had any baseline measure, 34% had any measure within a month of the 12-week date, and ASSIST-Lite was almost never recorded. Patient-reported engagement ratings and the EQ-5D-5L, collected by PSWs, also declined over follow-up, most steeply in the PS-CM arm, where fewer sessions were attended. Outcomes collected at PS sessions are therefore only available for participants who attend, which would bias comparisons between arms if CM increases attendance. A confirmatory trial would need clinical and quality-of-life outcomes to be collected by researchers independently of PS sessions, or obtained from linked routine datasets, with baseline measures taken before the intervention begins.

### Attendance

The difference in on-time attendance between arms was seen in both the treatment and tapering periods, and also for usual-care appointments during weeks 0–12. However, it is based on six clusters, the arms differed in recruitment and composition, and no adjustment or inference was attempted, so it should not be interpreted as an estimate of effect. After adjustment for arm, the between-cluster variance in attendance was estimated at zero. With six clusters, this is also consistent with small positive ICCs, so the sample size for a confirmatory trial should draw on external estimates as well as this one.

### Strengths and limitations

The trial was conducted in routine NHS teams, including specialist homelessness teams, and CM was delivered by PSWs already employed by the trust, as it would be in practice. Progression criteria and their thresholds were prespecified. The study was limited to one trust in two inner London boroughs, which may limit generalisability to other areas. The small number of clusters and the unmasked recruitment limit what can be concluded about differences between arms. The protocol’s denominator for PSW recruitment (PSWs approached) could not be measured, the follow-up windows for clinical-record outcomes were wider than those in the protocol, and the cost analysis was restricted to contacts recorded in the clinical record.

### Implications for a confirmatory trial

The findings support progression to a confirmatory trial with the following changes:

- more clusters, with PSWs identified for each cluster before randomisation;
- recruitment procedures that reduce differential selection between arms (for example, identification of participants before randomisation, or recruiters unaware of allocation);
- clinical outcomes and the EQ-5D-5L collected by researchers at fixed timepoints, independently of PS sessions, with a research baseline assessment; and
- additional strategies to increase consent, informed by the qualitative findings.

### Conclusion

A confirmatory cluster randomised trial of PSW-delivered CM to promote attendance among people with DDp appears feasible, provided that recruitment and the collection of outcome data are changed. PSWs delivered CM with adequate adherence, and attendance at PS sessions, the proposed primary outcome, was recorded for 97% of sessions offered.

## Data Availability

All data produced in the present study are available upon reasonable request to the authors

## Declarations

### Ethics

The study was approved by the London – Bloomsbury Research Ethics Committee (REC reference 24/LO/0264) on 5 June 2024. All participants gave written informed consent.

### Trial registration

ISRCTN90137206, registered 5 July 2024.

### Funding

This study is funded by the National Institute for Health and Care Research (NIHR) Research for Patient Benefit programme (NIHR204991). The views expressed are those of the author(s) and not necessarily those of the NIHR or the Department of Health and Social Care.

### Declaration of interest

NM has received, through her university, King’s College London, research funding from Mundipharma Research Ltd. (pharmaceutical company that produces a naloxone nasal spray). She is currently working with a tech company (CMI) to develop smart phone Apps to deliver digital contingency management and appointment reminders. SJ conducts publicly funded training and research in psychological interventions for people with psychosis and consults nationally on psychological intervention training curricula through King’s College, London and South London and Maudsley NHS Foundation Trust, and is employed in the NHS in Lambeth (a study site).

## Acknowledgements

We thank the participants, peer support workers, CMHT staff, the PPIE group and the Trial Steering Committee.

## Notes

### Competing Interest Statement

NM has received, through her university, Kings College London, research funding from Mundipharma Research Ltd. (pharmaceutical company that produces a naloxone nasal spray). She is currently working with a tech company (CMI) to develop smart phone Apps to deliver digital contingency management and appointment reminders. SJ conducts publicly funded training and research in psychological interventions for people with psychosis and consults nationally on psychological intervention training curricula through Kings College, London and South London and Maudsley NHS Foundation Trust, and is employed in the NHS in Lambeth (a study site).

### Clinical Trial

ISRCTN90137206

### Author Declarations

Ethics committee of UK National Research Ethics Service London - Bloomsbury Research Ethics Committee (REC Ref 24/LO/0264) gave ethical approval for this work on 5th June 2024.

