## Supplementary Tables 1,2,3,4 & 5 for "Contingency management delivered by peer support workers to promote attendance among people with psychosis and drug or alcohol problems: a cluster randomised feasibility trial (COMPEERS)"

**Corresponding authors:** Nicola Metrebian (nicola.metrebian@kcl.ac.uk); Suzanne Jolley (suzanne.jolley@kcl.ac.uk)


**Table S1.** Total and disaggregated 12-week costs by group (£, 2023/24)

| | PS+CM (n = 27) | | PS-CM (n = 13) | |
| --- | --- | --- | --- | --- |
| | Mean (SD) | Range | Mean (SD) | Range |
| Routine care | 956.54 (756.99) | 87.50 to 3304.10 | 833.98 (1776.18) | 35.13 to 6691.93 |
| COMPEERS | 312.06 (102.66) | 69.67 to 456.00 | 272.91 (160.57) | 0.00 to 503.63 |
| CM vouchers | 52.59 (46.04) | 0.00 to 150.00 | 0.00 (0.00) | 0.00 to 0.00 |
| Hospital care | 229.54 (505.31) | 0.00 to 1438.00 | 284.50 (490.48) | 0.00 to 1438.00 |
| Prison | 0.00 (0.00) | 0.00 to 0.00 | 11.34 (40.88) | 0.00 to 147.40 |
| **Total costs** | **1486.50 (1025.56)** | **326.60 to 4506.00** | **1347.77 (1716.34)** | **353.73 to 6806.33** |

Costs in £ (2023/24 prices). Typeset as provided by the health economics analysis. PS+CM: peer support with contingency management; PS-CM: peer support without contingency management.

**Table S2.** Total and disaggregated 24-week costs (including 12-week costs) by group (£, 2023/24)

| | PS+CM (n = 27) | | PS-CM (n = 14) | |
| --- | --- | --- | --- | --- |
| | Mean (SD) | Range | Mean (SD) | Range |
| Routine care | 1809.64 (1144.01) | 201.50 to 4880.10 | 1653.72 (2323.53) | 171.53 to 9485.07 |
| COMPEERS | 408.97 (159.75) | 80.67 to 768.73 | 381.68 (208.23) | 0.00 to 700.67 |
| CM vouchers | 54.44 (46.77) | 0.00 to 150.00 | 0.00 (0.00) | 0.00 to 0.00 |
| Hospital care | 245.19 (545.07) | 0.00 to 2272.00 | 284.50 (490.48) | 0.00 to 1438.00 |
| Prison | 234.75 (1190.67) | 0.00 to 6190.80 | 21.06 (51.58) | 0.00 to 147.40 |
| **Total costs** | **2752.99 (1833.94)** | **657.27 to 8371.37** | **2340.96 (2612.99)** | **433.15 to 11184.87** |

Costs in £ (2023/24 prices). Typeset as provided by the health economics analysis. PS+CM: peer support with contingency management; PS-CM: peer support without contingency management.

**Table S3.** Number of EQ-5D-5L questionnaires completed at 0, 12 and 24 weeks (% of participants remaining in study)

| 0 weeks | | | 12 weeks | | | 24 weeks | | |
|---|---|---|---|---|---|---|---|---|
| PS+CM (n = 27) | PS-CM (n = 14) | Total (n = 41) | PS+CM (n = 27) | PS-CM (n = 14) | Total (n = 41) | PS+CM (n = 27) | PS-CM (n = 14) | Total (n = 41) |
| 22/27 (81.1) | 8/14 (57.1) | 30/41 (73.2) | 12/27 (44.4) | 1/14 (7.1) | 13/41 (31.7) | 7/27 (25.9) | 2/14 (14.3) | 9/41 (21.9) |

Typeset as provided by the health economics analysis. PS+CM: peer support with contingency management; PS-CM: peer support without contingency management.

**Table S4.** Adverse events and serious adverse events by arm

| | PS+CM (n = 27) | PS-CM (n = 14) | Total (n = 41) |
|---|---|---|---|
| Adverse events (AEs) | 117 (22) | 38 (11) | 155 (33) |
| Serious adverse events (SAEs) | 22 (10) | 12 (4) | 34 (14) |
| Death | 0 (0) | 1 (1) | 1 (1) |
| Hospitalisation or prolonged hospitalisation | 11 (7) | 8 (3) | 19 (10) |
| In custody | 9 (5) | 2 (2) | 11 (7) |
| Medically significant event | 2 (2) | 1 (1) | 3 (3) |
| Adverse reactions (ARs) | 0 (0) | 0 (0) | 0 (0) |
| Serious adverse reactions (SARs) | 0 (0) | 0 (0) | 0 (0) |

Cells show number of events (number of participants). Adverse reactions: events judged probably or definitely related to the intervention. PS+CM: peer support with contingency management; PS-CM: peer support without contingency management.

**Table S5.** Availability of QALY estimates at 12 and 24 weeks

| 12 weeks | | | 24 weeks | | |
|---|---|---|---|---|---|
| PS+CM (n = 27) | PS-CM (n = 14) | Total (n = 41) | PS+CM (n = 27) | PS-CM (n = 14) | Total (n = 41) |
| 12/27 (44.4%) | 2/14 (14.3%) | 14/41 (34.1%) | 7/27 (25.9%) | 2/14 (14.3%) | 9/41 (21.9%) |

QALY: quality-adjusted life year. Typeset as provided by the health economics analysis. PS+CM: peer support with contingency management; PS-CM: peer support without contingency management.
